# Groundworkers: a composable architecture for vocabulary reasoning in OMOP

**DOI:** 10.64898/2026.12.17.26370732

**Authors:** Georgina Kennedy, Nico Loesch, Ghazaleh Niknam Shirvan, Brianna Argall, Tim Churches, Lois Holloway, Geoff Delaney

## Abstract

**Objectives:** Working with standardised clinical data requires specialist expertise in clinical terminology, data representation and research methodology. We developed Groundworkers, an open-source architecture for combining computational methods and specialist knowledge within the Observational Medical Outcomes Partnership (OMOP) ecosystem.

**Materials and Methods:** Groundworkers provides concept search, mapping, vocabulary relationship traversal and verification through interfaces for software applications and AI agents. Specialist functionality, knowledge and workflow guidance can be developed and distributed independently. We assessed computational correctness, retrieval performance, consistency across interfaces and deployment configurations, and the integration of independently developed extensions.

**Results:** Implementations support source data mapping, vocabulary extension, clinical data representation, cohort and quality indicator development, external terminology integration and drug comparator selection using observational research findings. Four runtime plugins and one prompt pack operated together without modification of the core software. All 6,835 applicable comparisons across 977 sampled concepts agreed with independent SQL queries. Approximate vector retrieval achieved 98.85% mean top-10 agreement with exhaustive search in the offline deployment. Incomplete results arising from filtered approximate search were recovered through exhaustive search. Core vocabulary operations remained available without AI models.

**Discussion:** Existing vocabulary services allow applications to share terminology operations. Groundworkers extends this approach to the specialist methods and knowledge used alongside them, allowing contributions from different areas of expertise to be combined.

**Conclusion:** Groundworkers provides infrastructure for the collective development of vocabulary reasoning capabilities for observational health research.

## 1. BACKGROUND AND SIGNIFICANCE

Source data mapping, vocabulary curation and cohort design in the Observational Medical Outcomes Partnership (OMOP) ecosystem rely on many of the same vocabulary operations: finding concepts from names or codes, identifying standard equivalents, navigating hierarchies and examining relationships. Vocabulary reasoning involves the application of these operations and the interpretation of their results, drawing on specialist expertise that varies with the data, clinical domain and research question. ^1,2^ There is therefore considerable scope for sharing computational infrastructure without prescribing how individual problems should be solved.

### 1.1 Vocabulary reasoning infrastructure

Implementing a common set of vocabulary operations requires careful interpretation of vocabulary relationships. The OMOP Standardized Vocabularies, which underpin the OMOP Common Data Model (CDM), comprise millions of concepts linked by tens of millions of relationships. ^3^ Although these relationships are represented in a common relational structure, their semantics vary between source terminologies. Not all relationships can be used to establish hierarchical membership, identify equivalent concepts or infer clinical associations. Distinguishing relationships according to their role in vocabulary reasoning ^4^ provides a basis for implementing graph operations consistently over the existing vocabulary tables.

A range of approaches to concept retrieval and ranking have been developed for both interactive and automated mapping in OMOP. ^5–7^ Different mapping tasks may warrant different retrieval methods, and modular mapping frameworks allow the method used to select among candidates to be interchanged. ^8^ Where computational methods differ between applications, it can be difficult to establish whether disagreement over a mapping reflects a difference in clinical interpretation or in the retrieval and ranking of candidate concepts. Terminology services have long allowed multiple applications to share vocabulary operations, ^9,10^ and several have been developed specifically for OMOP. ^11–13^ These services make vocabulary operations reusable. Where specialist resources such as mapping conventions, clinical knowledge and task-specific methods are implemented within individual applications, their reuse and combination with other resources become dependent on those applications.

### 1.2 Collective development of vocabulary reasoning resources

Experience with community mapping repositories indicates that sharing completed mappings is of value to those undertaking new mappings. ^14,15^ There is also scope to share the computational methods, terminology conventions and clinical knowledge used to produce these mappings.

Mapping an assessment item from a research registry, for example, may require knowledge of the data-collection instrument, the interpretation of local response codes, the representation of calculated or summary scores, and OMOP conventions for standard concepts and domains. Although each of these forms of knowledge has applications in its own right, resolving a particular mapping may require several of them to be used together.

The development and maintenance of these resources need not be undertaken by the same groups or within the same applications. Common vocabulary reasoning infrastructure could allow specialist groups to contribute within their respective areas of expertise, making their work available both for reuse in other research activities and for use in combination with complementary resources.

### 1.3 Agent-mediated vocabulary reasoning

In conventional software, developers generally need to anticipate when a computational capability should be invoked, how its results should be interpreted and what operations should follow. Language-model agents can make these decisions in response to a given problem, drawing on available capabilities and specialist knowledge. This creates opportunities to apply independently developed resources to problems for which no dedicated workflow exists.

Recent work has used the Model Context Protocol (MCP) ^16^ to make OMOP vocabulary operations available to agents, ^17,18^ and agents equipped with vocabulary tools have improved on models without vocabulary access in mapping and concept-set authoring. ^2,17^ Realising the broader potential of this approach requires attention not only to the implementation of computational capabilities, but to how they are described, what knowledge is available to inform their use and how agents are guided in their application. ^2,19,20^

## 2. OBJECTIVE

We describe Groundworkers, an open-source architecture for the collective development of vocabulary reasoning resources in OMOP. Groundworkers combines shared vocabulary operations with mechanisms through which specialist computational capabilities, contextual knowledge and workflow guidance can be developed independently and used together. The same capabilities can be used programmatically, through human-facing applications or by language-model agents.

This paper presents the architecture and its extension mechanisms, assesses computational correctness, retrieval behaviour and consistency across interfaces and deployment configurations, and examines the integration and functional scope of implemented extensions.

## 3. MATERIALS AND METHODS

### 3.1. Design principles

The design principles in Table 1 address the implementation of shared vocabulary operations, the independent development of specialist resources and their use under different operational conditions.

**Table 1.**
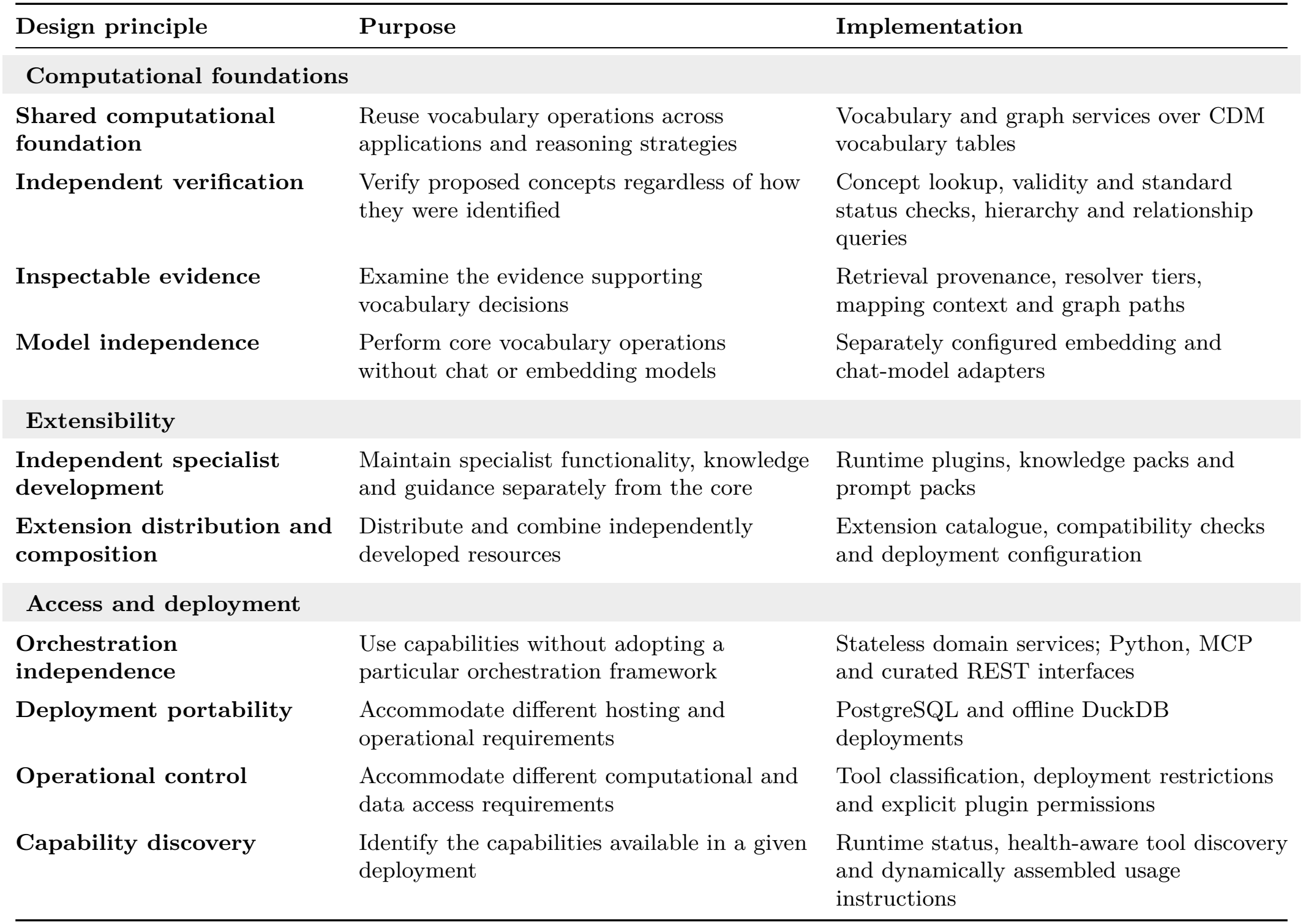
Design principles and their implementation in Groundworkers.

| **Design principle** | **Purpose** | **Implementation** |
|---|---|---|
| **Computational foundations** |  |  |
| **Shared computational foundation** | Reuse vocabulary operations across applications and reasoning strategies | Vocabulary and graph services over CDM vocabulary tables |
| **Independent verification** | Verify proposed concepts regardless of how they were identified | Concept lookup, validity and standard status checks, hierarchy and relationship queries |
| **Inspectable evidence** | Examine the evidence supporting vocabulary decisions | Retrieval provenance, resolver tiers, mapping context and graph paths |
| **Model independence** | Perform core vocabulary operations without chat or embedding models | Separately configured embedding and chat-model adapters |
| **Extensibility** |  |  |
| **Independent specialist development** | Maintain specialist functionality, knowledge and guidance separately from the core | Runtime plugins, knowledge packs and prompt packs |
| **Extension distribution and composition** | Distribute and combine independently developed resources | Extension catalogue, compatibility checks and deployment configuration |
| **Access and deployment** |  |  |
| **Orchestration independence** | Use capabilities without adopting a particular orchestration framework | Stateless domain services; Python, MCP and curated REST interfaces |
| **Deployment portability** | Accommodate different hosting and operational requirements | PostgreSQL and offline DuckDB deployments |
| **Operational control** | Accommodate different computational and data access requirements | Tool classification, deployment restrictions and explicit plugin permissions |
| **Capability discovery** | Identify the capabilities available in a given deployment | Runtime status, health-aware tool discovery and dynamically assembled usage instructions |

A proposed vocabulary decision can be subjected to computational checks without reproducing the reasoning that led to it. Groundworkers makes these checks available regardless of whether candidate concepts were identified through automated mapping, generative inference or human judgement.

### 3.2 Layered architecture

Groundworkers is part of a layered software stack in which vocabulary representation, retrieval and traversal are implemented in independently maintained libraries (Figure 1).

**Figure 1.**
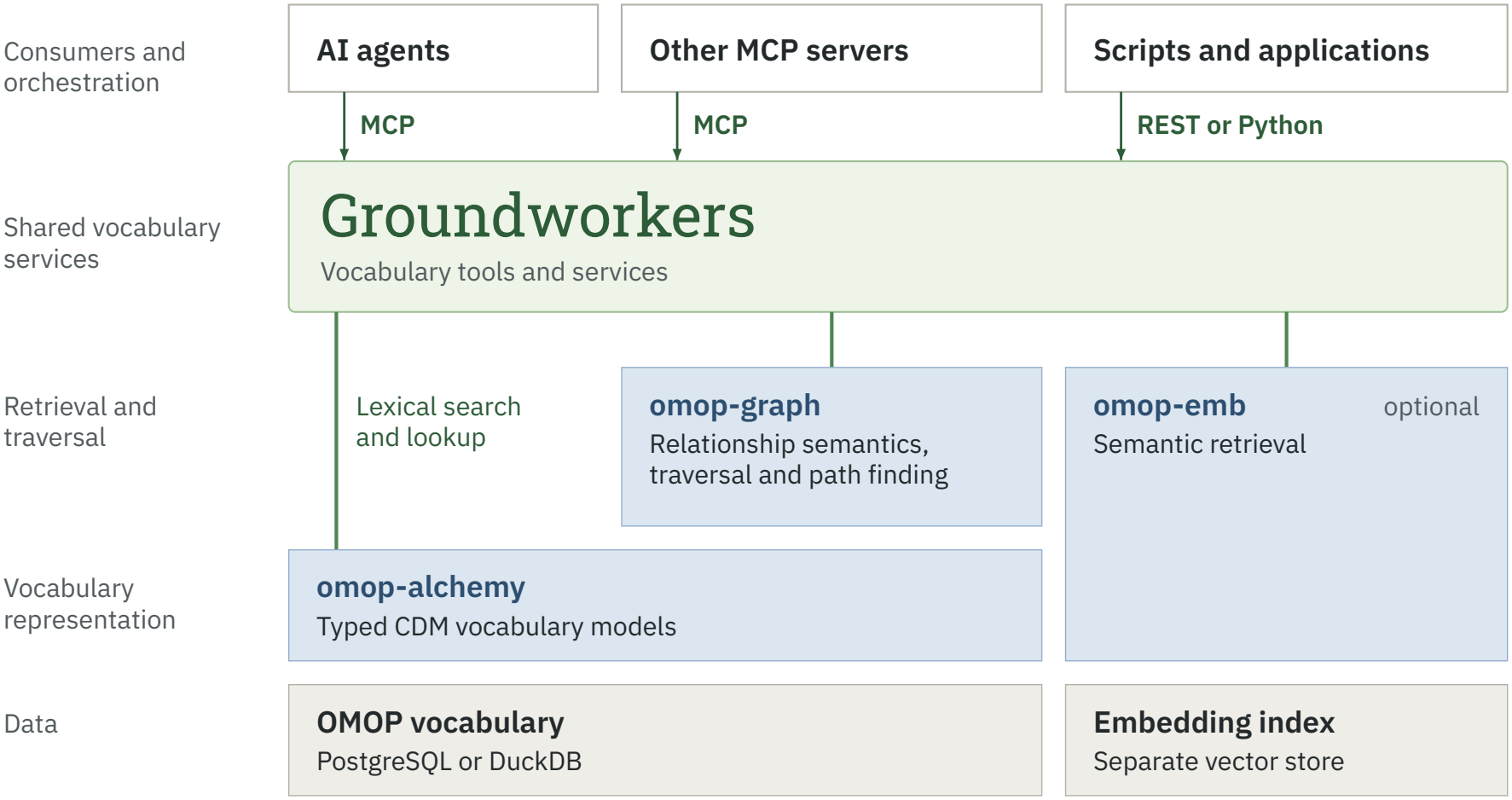
Layered architecture of the vocabulary stack.

omop-alchemy ^21^ provides a typed representation of the CDM vocabulary tables, omop-graph ^4^ implements relationship-aware graph traversal, and omop-emb ^22^ provides infrastructure for embedding-based retrieval. These libraries can be used independently of Groundworkers and developed in response to requirements from other applications.

Groundworkers ^23^ builds on these libraries to provide shared vocabulary services and mechanisms for incorporating specialist functionality and knowledge.

### 3.3 Internal architecture and capabilities

Groundworkers implements vocabulary operations as domain services, with adapters providing access to the vocabulary database, graph runtime, embedding index and optional chat model. MCP tools expose task-oriented functionality built on these services, which can also be accessed through Python and REST (Figure 2).

**Figure 2.**
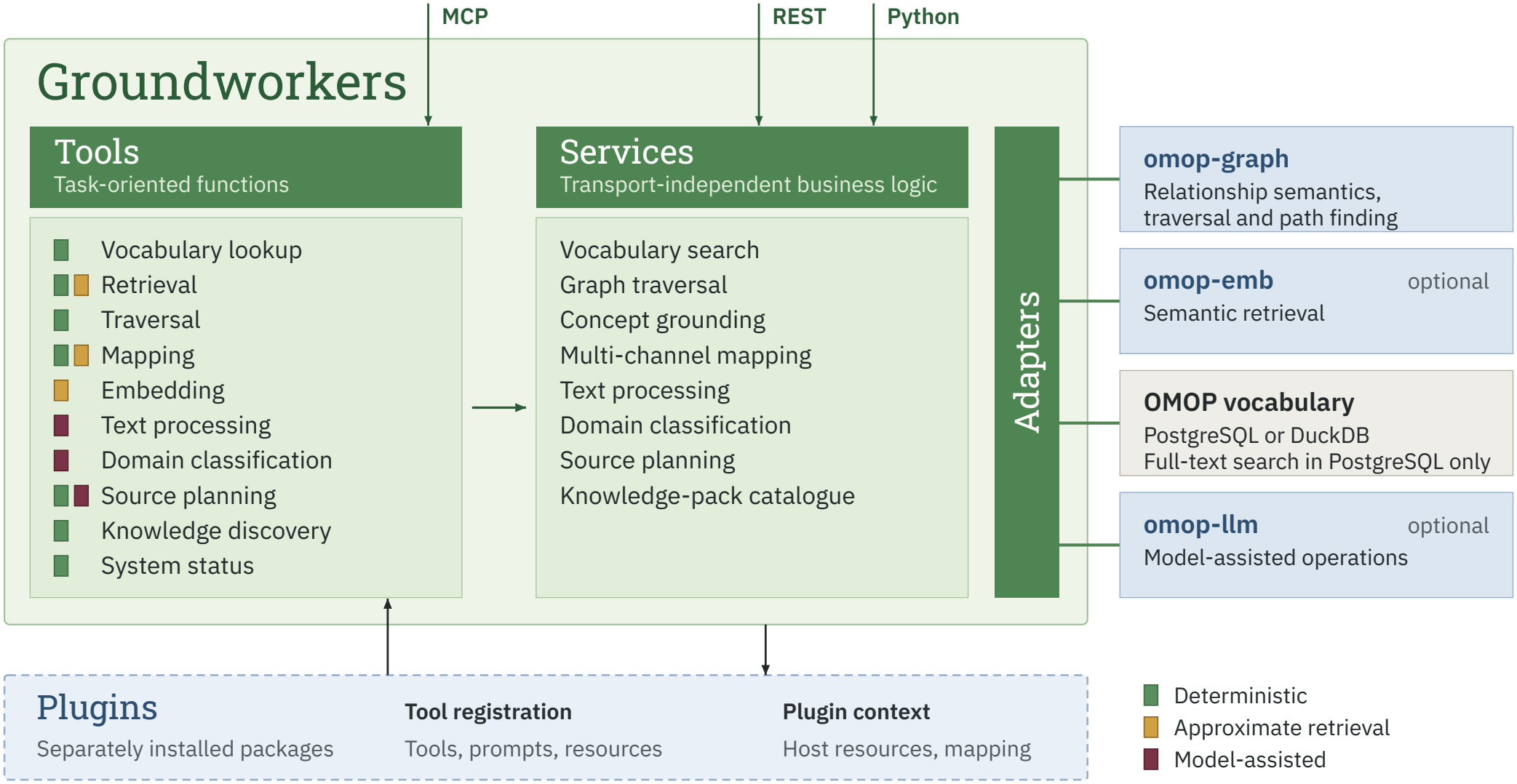
Internal architecture of Groundworkers, showing the separation of interfaces, domain logic and external dependencies, and the integration of independently installed plugins.

Concept lookup, validity checks, standard mappings and relationship-aware traversal operate directly on recorded vocabulary content. Grounding and mapping services combine these operations with lexical, full-text and embedding-based retrieval, retaining information about how candidate concepts were identified and their relevant vocabulary context. Retrieval excludes retired concepts by default; callers can include them when interpreting historical source data. Optional model-assisted services support term decomposition, domain classification and source mapping planning.

The fully configured release exposes 40 core MCP tools across 10 functional groups (Supplementary Section S1). Tools use common concept representations and structured response schemas. Input bounds are declared in tool schemas, and potentially large responses are subject to size limits, with pagination or explicit truncation indicators where applicable. Errors include machine-readable codes, retryability information and corrective guidance where available.

The vocabulary database, embedding model and chat model are independently configurable. Groundworkers supports shared PostgreSQL deployments and fully local operation using a read-only DuckDB bundle, neither requiring a separate graph database. Core vocabulary operations require only the CDM vocabulary tables; extensions may require additional resources, including those derived from patient records.

The hosted interfaces support concurrent requests, with blocking operations dispatched to bounded worker pools. PostgreSQL serving connections use statement timeouts and runtime database sessions default to read-only operation.

### 3.4 Extension and configuration mechanisms

Specialist computational functionality, contextual knowledge and workflow guidance can be developed and distributed independently of the core software. Deployment configuration determines which of these resources and core capabilities are available to applications and agents (Figure 3, Table 2).

**Table 2.** Maintenance, distribution and deployment control of extension and configuration mechanisms.

|  | **Runtime plugin** | **Knowledge pack** | **Prompt pack** | **Toolset configuration** |
|---|---|---|---|---|
| **Function** | Extend computational functionality | Supply contextual knowledge | Guide task execution and review | Select available capabilities |
| **Maintained by** | Specialist software and research groups | Vocabulary and domain experts; data providers | Workflow designers | Deployment operators |
| **Distributed as** | Independent Python package; catalogue record | Bundled or site-specific content folder | Content distribution or folder; catalogue record | Configuration |
| **Deployment control** | Package installation; explicit trust designation | Site packs replace bundled packs of the same name | Installation of the Prompt Registry plugin and packs | Backend and plugin configuration; permitted tool effects; withholding by cost or data class through the server interface |

**Figure 3.**
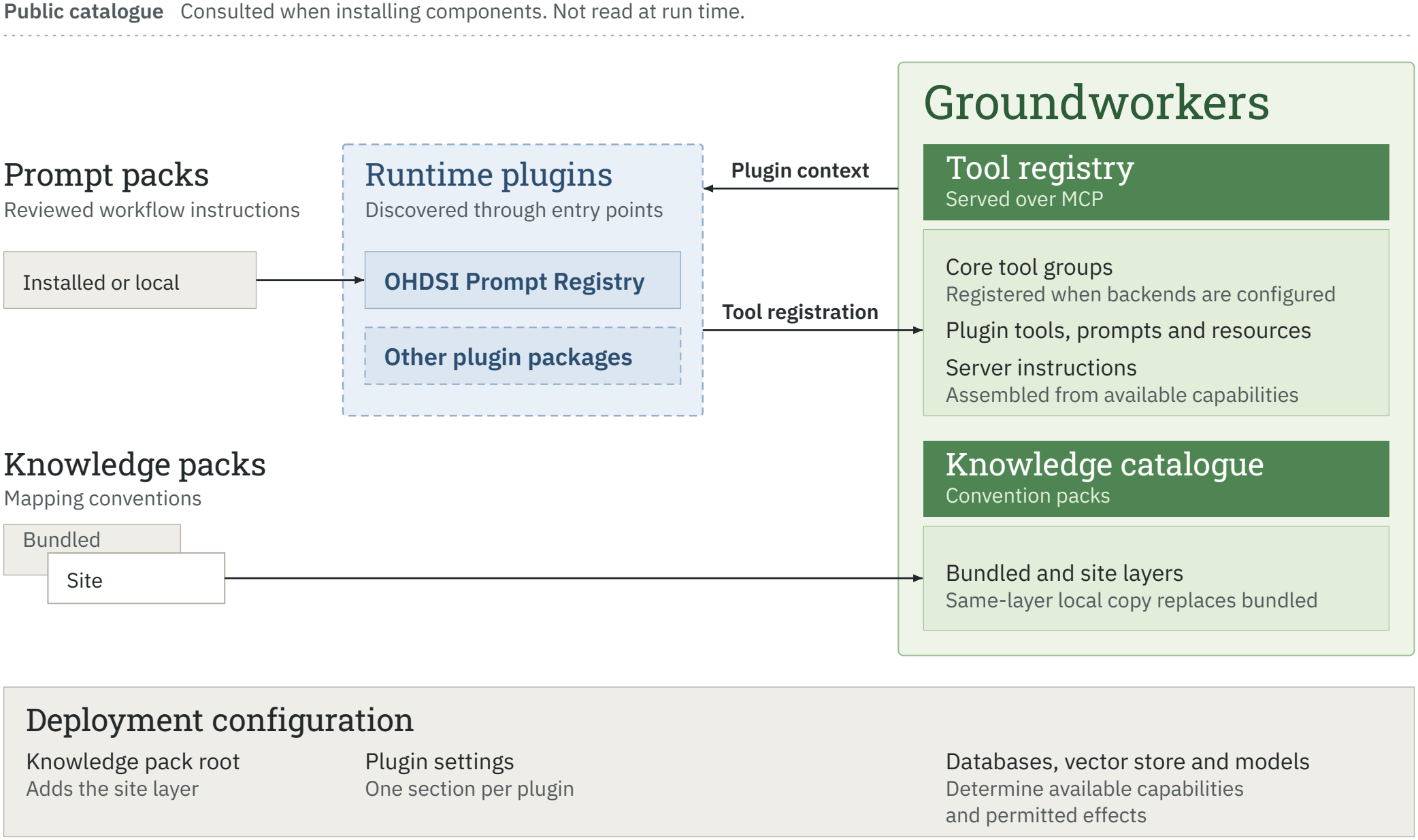
Composition of a Groundworkers deployment. Plugins, prompt packs and knowledge packs are incorporated through distinct mechanisms. Deployment configuration determines which capabilities are exposed to MCP clients and how they are described in the server instructions.

#### Runtime plugins

Plugins can build on the shared vocabulary services and expose specialist functionality alongside core operations through a common interface. They are distributed as separate Python packages and discovered through the `groundworkers.plugins` entry-point group. Plugins declare configuration requirements, initialise state and may register MCP tools, prompts and resources, with optional setup procedures and readiness checks.

Plugins receive a restricted context by default, providing access to vocabulary mapping services, knowledge packs and resources explicitly declared in their configuration. Operators can grant selected plugins a trusted context providing direct access to host database connections, embedding stores and model backends. The host handles failures during configuration, initialisation and registration and reports plugin status and diagnostic information.

#### Knowledge packs

Knowledge packs allow conventions governing the interpretation and use of vocabulary concepts to be maintained separately from the computational operations to which they apply. Packs may contain guidance, rules and examples alongside structured resources such as code lists, code maps and representation definitions. Their applicability can be specified by source system, instrument, source section or OMOP domain. Pack content is available through the knowledge discovery interface and programmatically to plugins, allowing the same resources to inform deterministic operations and model-assisted workflows.

#### Prompt packs

Prompt packs describe how to undertake a task, including the operations to perform, the evidence to consider and the expected form of the result. The OHDSI Prompt Registry plugin loads, validates and renders these packs. Packs declare their scope, applicability, version and tool dependencies, and can include examples, machine-validatable output schemas and human-readable review formats. They are maintained independently of the registry and the vocabulary services they use.

#### Deployment configuration

Tools declare their toolsets, backend dependencies, computational cost, data class and effects. Operators determine the available tools by configuring backends, plugins and permitted tool effects; tools that write to stored data are disabled unless explicitly permitted. Applications embedding the server can additionally withhold tools by cost or data class.

Capability exposure also reflects the operational state of configured services. Tools dependent on unavailable backends are withheld from MCP discovery, and server instructions are assembled to reflect the available capabilities. System status reports backend and plugin availability, including reasons for unavailable components.

#### Distribution and compatibility

A public catalogue records independently maintained components, including privately distributed implementations, their installation routes and declared compatibility. Groundworkers releases trigger requests for compatibility testing (Supplementary Section S6). A plugin template and contribution rules support independent development.

### 3.5 Technical assessment

We assessed the design principles in Table 1 through code inspection, automated tests, integration checks on vocabulary data and performance measurements. The assessment focused on properties for which correct behaviour could be established independently of semantic judgement. Performance on vocabulary reasoning tasks is being examined in a parallel study. Supplementary Section S3 links each design principle to its supporting evidence; assessment procedures and reproducibility instructions are provided in Sections S2, S4 and S10.

#### Deployment configurations

Groundworkers 0.19.1 was assessed in two supported deployment configurations using the 29 August 2026 release of the OMOP Standardized Vocabularies:

- A PostgreSQL study store containing 8.13 million concepts, using Snowflake Arctic Embed L (1,024 dimensions).
- A read-only DuckDB bundle containing 2.11 million concepts from a targeted Athena export, using Snowflake Arctic Embed 2 (256 dimensions), with embeddings for every valid concept in nine vocabularies.

Both configurations used hierarchical navigable small world (HNSW) indexes. Full-text retrieval uses PostgreSQL’s native text search facilities and is not implemented for the DuckDB backend, which uses exact vector scans for filtered embedding queries. The configurations represent different operational settings: a centrally maintained vocabulary store and a portable vocabulary distribution with targeted coverage. Corpus composition, embedding coverage and index settings are reported in Supplementary Section S1.

#### Functional verification

The automated test suite covers the shared implementation and backend-specific functionality. Advertised MCP tool schemas are checked against interface design rules. Contract probes exercised through the MCP transport assess input validation, response bounds, required evidence, hierarchy invariants and server responsiveness during computationally intensive operations. Tests were run in environments providing the capabilities relevant to each test (Supplementary Section S4).

Seven lookup, hierarchy, mapping and search operations were compared against independently written SQL. Concepts were sampled separately from each vocabulary corpus using deterministic selection rules, yielding 519 DuckDB and 458 PostgreSQL concepts. Retrieval provenance, attached mappings and graph paths were checked against the respective vocabulary tables.

Equivalent requests for shared operations were issued through Python, MCP (in-process and over stdio) and REST over HTTP, with checks repeated in a new process. Grounding behaviour was examined using a shared set of 20 clinical phrases in both deployments.

#### Capability availability and extension integration

Five configurations of embedding and chat-model availability were assessed using a common DuckDB vocabulary bundle, including a configuration with both model providers unreachable. Registered tools were exercised and tool discovery, usage instructions and runtime behaviour were checked against the configured services and their availability.

Groundworkers, four released runtime plugins and one prompt pack were installed together from PyPI in a clean environment, with core package integrity checked against distribution metadata. Selected functions of each extension were exercised. Faults were introduced during plugin import, prerequisite checks, build, registration and execution to examine their effects on the host and other available capabilities.

#### Retrieval performance

Unfiltered HNSW retrieval in the offline deployment was assessed using 200 queries, measuring latency and agreement with exact vector search. The effects of filtering on approximate retrieval in PostgreSQL were examined using 81 stored query vectors under four filter configurations. Searches returning fewer than ten results were repeated using exhaustive search. Retrieval under domain restrictions was also assessed using 100 query concepts in each of four domains. Index-level performance and retrieval through the application interface were measured separately, as filtering and fallback strategies can alter the execution path (Supplementary Section S5). Measurements used an Apple M5 Pro workstation with 48 GB RAM, local database and model services and unmodified released code.

### 3.6 Functional characterisation

Functional patterns were derived from the implemented extensions according to the role of the standard vocabulary in each computational task. Individual implementations could contribute to multiple patterns. Knowledge packs were characterised separately according to the scope of their contextual guidance. Distribution and development infrastructure and proposed extensions were excluded from the assessment.

## 4. RESULTS

### 4.1 Implemented extensions

Four runtime plugins and one prompt pack have been publicly released (Supplementary Section S6).

#### OHDSI Prompt Registry and OMOP Concept Grounding pack

The grounding pack specifies a workflow for mapping source items to standard concepts, verifying proposed targets and reporting mapping decisions and ambiguities in a structured form. The registry makes the workflow available through MCP and supports output validation. The workflow and its output contract are versioned independently of the registry and vocabulary services.

#### Comparator Recommender

The Comparator Recommender integrates the comparator-selection backend of the OHDSI Question Structurer. Candidate comparators are ranked by precomputed cross-database similarity statistics and can be filtered by the number of contributing databases. The plugin exposes aggregate results of upstream patient-level analyses without providing access to individual records or general-purpose database queries.

#### OMOP Semantic Projection

Reusable shapes describe how clinical information is represented in the CDM, and bindings specify how source fields populate these representations. The plugin supports shape discovery, structural validation of bindings and projection of mapped records into CDM row fragments.

#### Delta Vocabulary Management

The gw-delta-vocab extension validates and combines independently maintained vocabulary releases with a host OMOP vocabulary, resolving hierarchical relationships across the combined content. It produces DuckDB vocabulary profiles with recorded input versions and checksums. Unlike the other released plugins, it contributes to the preparation of vocabulary resources rather than extending the MCP tool interface.

All five components were installed together in a clean environment, increasing the registered MCP interface from 40 to 53 tools and from four to ten prompts. Selected functions of each component were exercised, and the integrity of the installed Groundworkers package was confirmed against its distribution metadata. Tested versions, procedures and outcomes are reported in Supplementary Section S6.

### 4.2 Technical verification

All 1,574 collected test cases passed across the assessed environments. A separate DuckDB runtime assessment passed all 39 tests with plugin discovery disabled. Supplementary Section S4 reports results by environment.

Table 3 summarises the findings against the design principles introduced in Section 3.1.

**Table 3.** Technical verification of the Groundworkers design principles.

| **Design principle** | **Assessment** | **Findings** |
|---|---|---|
| **Computational foundations** |  |  |
| **Shared computational foundation** | Equivalent requests through Python, MCP and REST | Shared operations returned equivalent content |
| **Independent verification** | Comparison of vocabulary operations against independently written SQL | All 6,835 applicable comparisons agreed with the reference queries |
| **Inspectable evidence** | Verification of retrieval provenance, mappings and graph paths against vocabulary data | All examined evidence was supported by the underlying vocabulary tables. Omitted retrieval channels were reported |
| **Model independence** | Operation across model configurations, including unavailable providers | Core vocabulary operations remained available. Operations requiring unavailable models returned explicit errors |
| **Extensibility** |  |  |
| **Independent specialist development** | Installation of released extensions, core package integrity checks and deliberate plugin faults | Extensions operated without modifying the core package. Tested plugin failures did not prevent access to core vocabulary services |
| **Extension distribution and composition** | Installation and joint operation of independently released components | Four runtime plugins and one prompt pack were installed together and selected functions exercised alongside core services |
| **Access and deployment** |  |  |
| **Orchestration independence** | Invocation through Python, MCP and REST interfaces | Shared operations were accessible through the assessed interfaces without a prescribed workflow |
| **Deployment portability** | Computational verification in PostgreSQL and DuckDB; backend-specific runtime checks | Both deployments passed the applicable correctness checks and reported their respective capabilities |
| **Operational control** | Inspection of tool exposure controls and plugin context mechanisms; extension integration checks | Tools declared cost, data and effect classes; tools that write to stored data were disabled by default. Plugins received a restricted context unless designated as trusted, and direct access to host database resources required that designation |
| **Capability discovery** | Comparison of registered tools, usage instructions and runtime status against configured services | Tool availability and instructions reflected configured services. Tools requiring unreachable model providers were withheld from MCP discovery. Runtime status identified unavailable full-text search in DuckDB |

#### Computational correctness and interface consistency

All 6,835 applicable comparisons across 977 sampled concepts agreed with independently written SQL. The vocabulary tables also supported all 641 retrieval provenance claims, 287 attached mappings and 328 returned graph path steps. One requested ancestor path was excluded by a domain restriction; removing the restriction returned the expected path.

Equivalent requests returned consistent content across the assessed interfaces and when repeated in a new process.

#### Capability availability

Core vocabulary operations remained available across all five model configurations. When both model providers were configured but unreachable, 29 of the 40 registered tools remained discoverable through MCP. Eight tested calls requiring live models returned explicit backend-unavailable responses. Operations using stored vectors remained available, and candidate assembly reported which retrieval channels had been omitted.

#### Plugin failures

Deliberate faults during plugin discovery, initialisation, registration and execution did not prevent core lookup and search operations. Duplicate plugin identities were reported and skipped, and failed registration did not leave partially registered tools. An unresponsive plugin can delay server availability during initialisation, for which there is currently no overall timeout.

#### Retrieval behaviour

In the DuckDB deployment, unfiltered approximate vector search achieved mean top-10 agreement of 98.85% and top-1 agreement of 100% with exhaustive search. Median index search latency was 10.60 ms, compared with 107.66 ms for the complete tool path, including query embedding.

In PostgreSQL, the effect of filtering on approximate retrieval varied with the query restrictions. All unfiltered searches and searches restricted to active concepts returned ten results. Restriction to active standard concepts reduced this proportion to 96.3%, and restriction to active Condition concepts reduced it to 64.2%. Exhaustive follow-up recovered ten eligible matches in every case where approximate search returned fewer. In a separate assessment using query concepts drawn from the requested domains, all searches returned ten results. Filtered retrieval in DuckDB uses exact vector scans.

Grounding returned candidates for 20 of the 20 shared clinical phrases in PostgreSQL and 15 in DuckDB. Candidate assembly returned results for 20 and 16 phrases, respectively. The two deployments differed in vocabulary coverage, embedding models and available retrieval channels.

Detailed correctness checks and retrieval measurements are reported in Supplementary Sections S1–S5.

### 4.3 Functional patterns

Five functional patterns were identified according to the role of the standard vocabulary in the computational task (Table 4). The patterns were not mutually exclusive. Beyond source mapping, the vocabulary was used in developing new representations, constructing clinical definitions and interpreting external terminologies and empirical evidence.

**Table 4.**
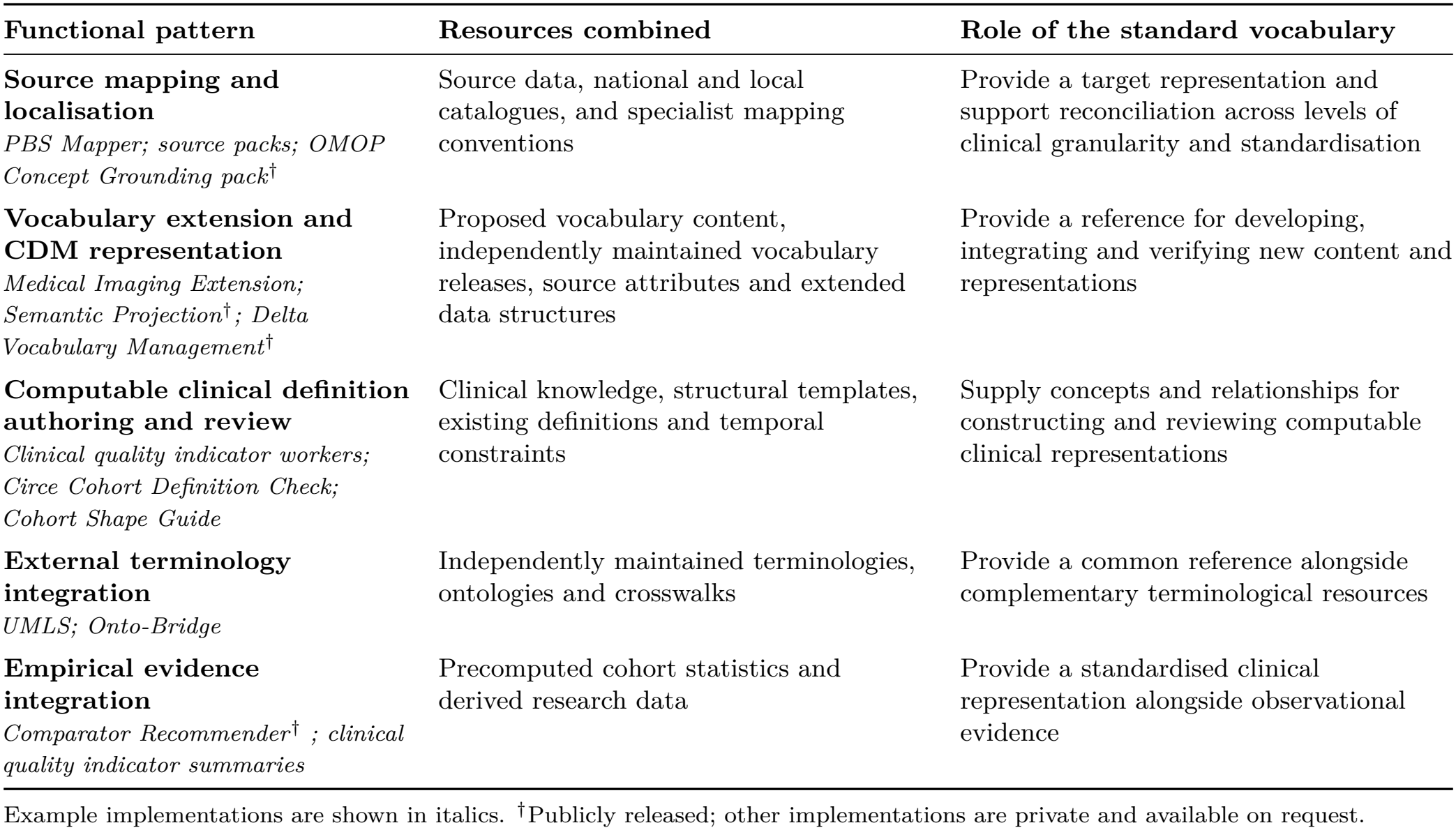
Functional patterns identified across Groundworkers implementations.

**Table S1.** Content and retrieval settings for the two deployments. Concept validity is defined by a null invalidation reason. Standard concepts in this table are valid rows flagged as standard.

| Measure | PostgreSQL study store | DuckDB offline bundle |
|---|---|---|
| Concept rows | 8,129,609 | 2,107,670 (25.9% of the study store) |
| Valid concepts | 5,824,512 | 1,271,656 |
| Valid standard concepts | 3,474,713 | 911,419 |
| Relationship rows | 50,302,102 (all valid) | 16,532,800 (all valid) |
| Stored embeddings | 7,044,827 | 1,258,442 |
| Valid concepts with an embedding | 5,236,975 across 111 vocabularies | 1,258,442 across nine vocabularies |
| Embedding model and dimensions | Snowflake Arctic Embed L (MLX Community), 1,024 | Snowflake Arctic Embed 2 568M (Ollama), 256 |
| Vector and index precision | Single-precision stored vectors, half-precision HNSW index | Single-precision stored vectors and HNSW index |
| Lexical search | Exact, normalised and full-text search | Exact search and scoped normalised search |

**Table S2.** Core MCP tool groups in Groundworkers 0.19.1.

| Group | Tools | Availability |
|---|---|---|
| Concept (12) | concept_get, concept_by_code, concept_list, concept_ancestors, concept_descendants, concept_relationships, concept_equivalency_path, concept_path, concept_neighbors, concept_associations, concept_extended_inheritance, concept_map_to_standard | Vocabulary tables and graph runtime |
| Resolver (1) | concept_ground | Graph runtime |
| Search (3) | concept_search_exact, concept_search_fulltext, concept_navigate_to_standard | Vocabulary tables; full-text search in PostgreSQL only |
| Mapping (8) | concept_search_normalized, concept_candidate_bundle, concept_nearest_standard_ancestor, concept_shared_standard_ancestor, concept_mapping_context, concept_map_to_value, concept_resolve_mapping_expression, mapping_evaluate_candidates | Vocabulary tables; some operations also use the graph runtime or embeddings |
| Embedding (5) | embedding_index_status, embedding_neighbours, embedding_search, embedding_search_batch, embedding_encode | Embedding index configured |
| Text (4) | text_normalize, text_mapping_cleanup, text_decompose, text_disambiguate | Chat model reachable |
| Domain (1) | domain_classify | Chat model reachable |
| Source planning (2) | source_plan, source_plan_assisted | Assisted planning requires a chat model |
| Knowledge (2) | knowledge_catalogue, knowledge_pack | Bundled or configured packs |
| System (2) | system_status, system_vocabulary_catalogue | Always registered |

### 4.4 Scope of contextual knowledge

Three levels of contextual knowledge were identified across the knowledge packs examined:

- **Standards-level knowledge:** conventions governing the interpretation and use of standard vocabularies and data models, such as standard concept selection and domain assignment.
- **Domain-level knowledge:** conventions specific to a clinical or research domain, such as appropriate levels of concept granularity for medicines and measurements, the representation of genomic findings and the interpretation of composite assessment scores.
- **Local knowledge:** conventions arising from particular data-collection systems, institutional practices or operational workflows, such as the interpretation of source fields, locally defined response codes and administrative classifications.

These conventions were represented through textual guidance, rules, examples and structured resources, including code lists and code maps. A single computational task may draw on resources from all three levels.

A runtime check confirmed that a configured knowledge pack with the same layer and name replaced the bundled pack in its entirety.

The inventories of implementations and knowledge packs are provided in Supplementary Sections S7 and S8.

## 5. DISCUSSION

### 5.1 Shared computational foundations

Terminology services have long provided a means of sharing vocabulary content and operations across applications. ^9,10,24^ Standardisation of vocabulary content does not, however, ensure consistency in its computational interpretation. In OMOP, decisions about which relationships support hierarchy navigation, mapping and other graph operations affect the behaviour of the applications built upon them. Existing OMOP vocabulary services, including WebAPI, Hecate and OMOPHub, provide reusable vocabulary operations but differ in the computational evidence they return. ^11–13^ Groundworkers makes the interpretation of vocabulary relationships explicit and retains evidence of how candidate concepts and their standard equivalents were identified (Supplementary Section S9).

Consistency in vocabulary reasoning does not necessarily imply that applications should arrive at the same decisions. Access to a common set of computational operations and their supporting evidence makes it easier to establish whether differences arise from the implementation of those operations or from the clinical and methodological judgements made in their application. Common interface contracts also allow expectations about the behaviour of these operations to be established and tested independently of the applications that consume them.

Vocabulary updates have been shown to alter the concepts resolved by most cohort definitions in the OHDSI Phenotype Library, ^25^ and defects in hierarchical relationships reduce the recall and precision of cohort queries. ^26^ There is considerable value in investigating such problems at the level of the shared infrastructure. The incomplete result sets identified in filtered vector retrieval, for example, are relevant to any workflow using the affected operations. Both the findings of this assessment and subsequent improvements to the retrieval implementation can benefit applications beyond those for which the assessment was undertaken. Realising these benefits requires coordination between the groups developing and maintaining the shared components, a recognised cost of platform-oriented software reuse. ^27^

### 5.2 Collective development of specialist resources

The expertise needed for vocabulary reasoning is distributed across communities whose primary responsibilities may have little to do with the development of vocabulary software. The registry mapping example in Section 1.2 illustrates how a single task can depend on knowledge maintained by the developers of a data-collection instrument, clinical specialists and the custodians of a data standard. The separation of domain knowledge from problem-solving methods has a long history in knowledge engineering. ^28,29^ Knowledge packs allow these groups to maintain both interpretive guidance and structured resources used in computational operations. A revision to the response-code conventions of a clinical assessment instrument, for example, need not require changes to the software that interprets its results.

The implemented extensions illustrate a broader range of opportunities for contribution. The Comparator Recommender makes the results of an independently conducted research program available for use in vocabulary reasoning. Delta Vocabulary Management allows vocabulary content to be maintained by its own custodians and incorporated into a shared computational environment. Methods for representing clinical information in the CDM and procedures for mapping source data can likewise be developed independently of the underlying vocabulary operations. The significance of these mechanisms lies in the ability to use contributions from different groups together, rather than simply in their independent development.

Bioconductor provides an established example of collective scientific software development in which specialist groups maintain packages around a shared computational foundation. ^30,31^ Within terminology infrastructure, WebAPI supports separately distributed plugins, WebAPI and Hecate integrate the externally maintained PHOEBE recommendations, and Snowstorm supports independently maintained terminology extensions. ^11,12,32^ MCP prompts and Agent Skills provide mechanisms for distributing procedural guidance. ^16,33^ Vocabulary reasoning provides a setting in which several of these forms of contribution may be needed within a single task. A comparable combination of mechanisms was not identified in the vocabulary infrastructure examined (Supplementary Section S9).

Collective development need not entail centralised maintenance of specialist resources or uniformity in their deployment. Institutions may differ in the computational resources available to them, the services they are permitted to use and the conditions under which software can access clinical data. Separating the distribution of capabilities from decisions about their local availability allows institutions to draw on a common body of work while retaining control over their own deployments.

The catalogue and release compatibility mechanisms provide a technical basis for distributing contributions while allowing their developers to retain responsibility for them. As the community develops, decisions about which capabilities should be maintained collectively in the core and which are better maintained by specialist groups will be matters of governance as much as software design.

### 5.3 Implications for agent-based workflows

Agent-based workflows provide a further opportunity to make use of independently developed resources. In conventional applications, the use of a specialist capability generally needs to be anticipated during software development. An agent can potentially identify and combine relevant capabilities as a problem is investigated. This is particularly relevant to vocabulary reasoning, where the knowledge and operations needed to resolve a particular item may become apparent only after initial retrieval and examination of the vocabulary.

Groundworkers assembles its tool list and usage instructions from the services and extensions available in a deployment. The capabilities available to an agent can therefore evolve independently of the software through which it accesses them. This places particular importance on communicating the capabilities and operational state of the infrastructure. In the assessment, tools dependent on unreachable model providers were withheld from discovery, and unavailable backends were identified through runtime status.

Agents must also distinguish findings about the vocabulary from limitations or failures of the operations used to investigate it. An unavailable retrieval channel, a truncated response and an exhaustive search returning no matches have quite different implications for subsequent reasoning. The structured response and error contracts provide a means of communicating these distinctions to consuming applications.

The filtered approximate retrieval results illustrate the importance of this distinction. A short or empty result may be interpreted as evidence that no suitable concept exists, rather than as a property of the retrieval method. Groundworkers reports the number of results requested and returned, and flagged an empty response in the assessment (Supplementary Section S5). The appropriate response may depend on the task: alternative retrieval methods may be warranted in some circumstances, while others may require specialist review. Separating the evidence returned by computational operations from the guidance governing their use allows such procedures to be developed and refined independently.

The architecture also provides a basis for investigating the contribution of external computational capabilities and specialist resources to agent reasoning. A companion study examines how performance on vocabulary reasoning tasks varies with the capabilities and guidance available to the agent.

### 5.4 Limitations

The implementations examined reflect the research and development activities of the contributing groups and are unlikely to capture the full range of potential applications. Experience with adoption and maintenance outside these groups is still limited. The comparison with related vocabulary infrastructure was based on documentation and source code inspection rather than comparative execution.

Computational verification was conducted on sampled concepts and selected operations. The relationship classification used by omop-graph is amenable to independent review, but its semantic interpretation was not independently adjudicated in this study. The retrieval assessment used exact vector search as the reference for approximate search; clinical relevance was not an assessment criterion. The two deployment configurations were selected to represent different operational settings and differ in several respects beyond the database engine. Performance under sustained concurrent load was not characterised.

Runtime plugins execute within the host process. Groundworkers restricts access to host-managed resources by default, with operators able to grant selected plugins a trusted context providing direct access to database engines and model backends. These controls govern access through the plugin interface rather than providing process-level security isolation; installed plugin code must therefore be trusted. Compatibility testing covered the released components examined here rather than all possible combinations of extensions. The vocabulary composition assessment used a synthetic release.

## 6. CONCLUSION

Groundworkers separates the computational interpretation of the OMOP vocabulary from the specialist resources and reasoning strategies built on it. The assessment demonstrated that independently developed components could be used alongside core vocabulary operations without modifying the shared implementation. Whether this approach facilitates wider community contribution and improves vocabulary reasoning in practice remains to be established.

## Data Availability

Groundworkers version 0.19.1 is openly available under the Apache License, Version 2.0, at https://github.com/AustralianCancerDataNetwork/groundworkers/tree/v0.19.1.
Machine-readable assessment evidence, validation scripts and supporting configurations are available at https://github.com/AustralianCancerDataNetwork/groundworkers-resource-paper. Further details of the assessment procedures, deployment configurations and technical findings are provided in the manuscript and supplementary material.
The study DuckDB vocabulary bundle is not distributed with this paper. Its redistribution is subject to the licensing conditions of the constituent vocabularies and derived embeddings. Access to the PostgreSQL study store and aggregate comparator data is subject to the applicable data access arrangements. The technical assessment did not access individual-level patient data.

## AVAILABILITY

The assessed Groundworkers release was 0.19.1 (tag v0.19.1; PyPI), released under the Apache License, Version 2.0. Assessments used the dependency versions locked for this release, including omop-graph 5.0.0, omop-emb 3.2.2, omop-alchemy 3.0.0 and oa-configurator 2.1.0. The source repositories and releases of the underlying vocabulary libraries are cited in the bibliography.

Supplementary material accompanying this paper provides details of the assessment procedures, deployment configurations and technical findings. Machine-readable assessment evidence, validation scripts and supporting configurations are available at https://github.com/AustralianCancerDataNetwork/groundworkers-resource-paper.

The study DuckDB vocabulary bundle is not distributed with this paper. Its redistribution is subject to the licensing conditions of the constituent vocabularies and derived embeddings. Access to the PostgreSQL study store and comparator data is subject to the applicable data access arrangements.

**Table S3.** Supporting evidence and scope of verification.

| Design principle | Implementation and evidence | Assessment boundary |
|---|---|---|
| Shared computational foundation | Common service layer used by every interface and by the implementations examined (S4, S7) | Implementations known to the development team; not adoption |
| Independent verification | Lookup, hierarchy and mapping services; independent SQL (S2, S4) | Sampled operations; relationship semantics held fixed |
| Inspectable evidence | Retrieval provenance, mappings and paths checked against vocabulary tables (S4) | Returned evidence, not exhaustive path discovery or clinical relevance |
| Model independence | Vocabulary services independent of model providers; five capability profiles (S4) | Representative calls, not every possible provider failure |
| Independent specialist development | Plugin discovery and fault handling; knowledge-pack replacement (S4, S8) | Selected faults; extensions run in-process |
| Extension distribution and composition | Clean installation of released extensions; catalogue compatibility requests (S6) | Selected functions; declared compatibility ranges not all exercised |
| Orchestration independence | Shared service layer; matched Python, MCP and REST requests (S4) | Shared operations only; retrieval differs by configuration (S5) |
| Deployment portability | Computational agreement and retrieval in PostgreSQL and DuckDB (S1, S4, S5) | Two deployments with different embedding models and retrieval channels |
| Operational control | Tool cost, data and effect classes; restricted and trusted plugin contexts; unit tests of class filtering and plugin trust; trust requirement observed for a released plugin (S6) | Source inspection and tests; plugins execute in-process, so the restricted context limits what a plugin is given, not what its code can do |
| Capability discovery | Tool registration, assembled instructions and runtime status (S4) | Tested capability profiles and backend status |

**Table S4.** Capability exposure and runtime behaviour under different model provider configurations.

| Configured providers | Registered (discover-able) | Observed behaviour |
|---|---|---|
| Neither provider | 30 (29) | Vocabulary operations worked. Model-assisted planning correctly reported that its provider was unavailable and was withheld from the MCP tool list. |
| Embeddings only | 35 (34) | Vocabulary and embedding operations worked. Model-assisted planning remained withheld from the MCP tool list. |
| Chat only | 35 (35) | Vocabulary and chat operations worked. Embedding tools were absent. |
| Embeddings and chat | 40 (40) | The representative vocabulary and model calls worked. |
| Both providers unreachable | 40 (29) | All 40 tools were registered, but the 11 depending on an unreachable provider were withheld from the MCP tool list, leaving the same 29 tools as with neither provider. Calls requiring a live model returned a provider-unavailable error, and system status reported the deployment as degraded. |

**Table S5.** Released components and assessed functionality.

| Component | Version | Assessment and outcome |
|---|---|---|
| OHDSI Prompt Registry | 0.6.0 | Retrieved the prompt catalogue and rendered a prompt. |
| OMOP Concept Grounding | 0.3.2 | Retrieved and rendered its prompt. Schema validation was outside the clean-install check. |
| Comparator Recommender | 0.4.0 | Checked readiness, found a target cohort and returned comparator recommendations for it. Setup operations and recommendation quality were outside the check. |
| OMOP Semantic Projection | 0.2.1 | Listed shapes, validated bindings and projected mapped records over MCP. A wrong-domain concept was rejected without producing rows. The site must list the plugin as trusted, because it reads the CDM. |
| Delta Vocabulary Management | 0.3.2 | Validated, installed and composed a release onto the study vocabulary, and served the resulting profile. Concepts from the release and the host vocabulary resolved over MCP. The release contained invented concepts. |

**Table S6.** Functional scope of inspected implementations.

| Functional pattern | Implementations | Supported functionality |
|---|---|---|
| Source mapping and localisation | PBS (Pharmaceutical Benefits Scheme) Mapper; source packs | Adapt mapping to particular source data |
| Vocabulary extension and CDM representation | Medical Imaging Extension; Semantic Projection<sup>†</sup>; Delta Vocabulary Management<sup>†</sup> | Work with additional concepts or data structures |
| Computable clinical definition authoring and review | CQI Workers; Circe Cohort Definition Check; Cohort Shape Guide | Work with computable clinical definitions |
| External terminology integration | UMLS; Onto-Bridge | Access external terms or crosswalks alongside OMOP |
| Empirical evidence integration | Comparator Recommender<sup>†</sup>; CQI summaries | Expose precomputed or derived research evidence |

<sup>†</sup>Publicly released. Other implementations are private and available on request.

**Table S7.** Scope of guidance in inspected knowledge packs.

| Scope | Examples | Guidance |
|---|---|---|
| Standards-level | Bundled conventions | Standard concept preference and domain selection |
| Domain-level | Drug and measurement guidance; neuropsychology | Granularity and interpretation of specialist assessments |
| Local | REDCap; NACC UDS v4 | Source-system and data-collection conventions |

**Table S8.** Mechanisms identified for independent contributions. “Not identified” means not found in the sources examined, not that the mechanism is absent.

| System | Software | Specialist knowledge | Workflow guidance |
|---|---|---|---|
| WebAPI | Separately distributed plugins; replaceable search providers | Dedicated integration of PHOEBE recommendations | Held in consuming applications |
| Hecate | Tools registered in source | Dedicated integration of PHOEBE recommendations | Tool descriptions |
| OMOPHub | Tool registration in the public MCP server; hosted backend not inspected | Not identified in available sources | MCP prompts; separately packaged Agent Skills |
| concept-omcp | Not identified | Not identified | Not identified |
| Snowstorm MCP server | Configuration of predefined MCP tools | Independently maintained terminology editions and extensions | Bundled Agent Skills |
| medical-terminologies-mcp | Modular tools registered in source | Mapping resources bundled with the software | Built-in server prompts |
| Groundworkers | Separately distributed plugins discovered through entry points; site trust required for database or model access | Bundled and separately configured knowledge packs | Prompt packs through the optional Prompt Registry plugin |

## DECLARATIONS

### Ethics and data use

The technical assessment used vocabulary data, synthetic records and existing aggregate research outputs; it did not access individual-level patient data.

### Author contributions

GK conceived, designed and developed Groundworkers and omop-graph, led the technical assessment and prepared the original manuscript. NL developed omop-emb and maintains omop-graph; both provide foundational capabilities for Groundworkers. GNS contributed to the review and synthesis of the literature. GNS and BA both contributed to the associated empirical evaluation programme, the findings of which informed software development and refinement. TC contributed to the establishment and development of the broader research programme from which this work emerged. LH and GD provided research leadership, secured funding and supported the research programme. All authors contributed to the critical review of the manuscript and approved the final version.

### Use of AI assistance

Generative AI tools were used during software development and manuscript preparation. Claude (Anthropic) was used to assist with software implementation, and ChatGPT (OpenAI) was used to assist with manuscript organisation and refinement of written expression. The authors take responsibility for the software, its evaluation and the content of the manuscript.

## SUPPLEMENTARY MATERIAL

The supplementary material documents the assessment configurations, methods, findings and evidence limits. A sanitised machine-readable aggregate evidence package has been prepared for release but is not yet publicly available; full retained run records remain local pending access review.

### S1. DEPLOYMENT CONFIGURATIONS

Table S1 describes the two vocabulary deployments.

PostgreSQL 18.6 and pgvector 0.8.6 were used. The DuckDB deployment represents a targeted, file-based vocabulary distribution. There are several anticipated use cases and practical motivations for such distributions:

- **Portability**. A self-contained vocabulary database, including its embeddings and indexes, can be distributed as a single file without requiring the recipient to configure a database server.
- **Resource requirements**. Restricting the vocabulary corpus reduces storage, memory and index construction requirements, particularly where embeddings are included.
- **Application-specific coverage**. Many research activities require only a subset of the OMOP vocabularies. Targeted distributions can be assembled around the requirements of a clinical domain or research program, retaining the concepts and relationships required to support those activities.
- **Offline operation**. Self-contained vocabulary distributions support local development, education and training, reproducible experiments and use in environments where access to centrally hosted vocabulary services is unavailable or restricted.

The DuckDB export and embeddings covered SNOMED, ICD-10-CM, ICD-10-PCS, ICD-O-3, HemOnc, RxNorm, Cancer Modifier, OMOP Extension and LOINC, reflecting the requirements of oncology research and associated clinical data standardisation activities. Every valid concept in the selected embedding vocabularies had a vector in both deployments. The PostgreSQL embedding table also contained 1,807,852 vectors for invalidated concepts. Per-vocabulary coverage and index settings are provided in the accompanying configuration records.

#### Core MCP tool groups

Table S2 lists the 40 core MCP tools of the assessed release by functional group. Tools are registered only when their prerequisites are available.

### S2. ASSESSMENT PROCEDURES

#### Reference queries

Sampling was systematic by concept identifier, without stratification by domain or vocabulary. The selection expressions and reference SQL are retained in the validation records. Standard concept navigation used the same relationship classification in both implementations; agreement assesses its computational application, not its semantic correctness.

#### Integration checks

Interface comparisons used matched requests restricted to shared operations. Capability profiles covered the four combinations of enabled embedding and chat providers and a fifth with both providers configured but unreachable. Each ran in a fresh process against the same DuckDB bundle, with plugin discovery disabled; representative calls exercised every registered tool. Extension faults were introduced through the normal loading and execution paths. Retrieval benchmark procedures are reported alongside their results in S5.

### S3. EVIDENCE TRACEABILITY

### S4. TECHNICAL VERIFICATION

#### Computational agreement and returned evidence

The same seven vocabulary operations were verified against independent SQL queries in both deployments. Concepts were sampled separately from each vocabulary corpus using a deterministic selection rule, with the sampling interval adjusted to obtain approximately 500 concepts per deployment (concept_id % 4000 = 17 for DuckDB and concept_id % 18000 = 17 for PostgreSQL). Retrieval queries (25 per deployment) and concept pairs for equivalency and ancestor path checks (40 of each per deployment) were also selected separately from the respective corpora.

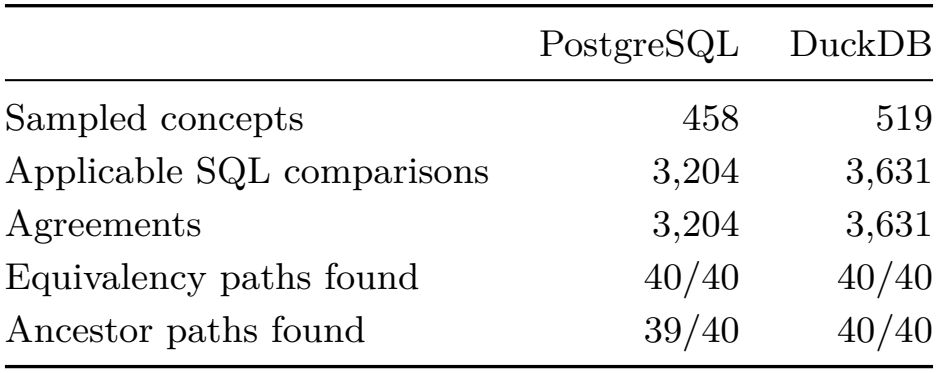

All applicable comparisons agreed with the independent SQL queries. One metadata sentinel in each deployment was excluded from two code-based comparisons because its code is shared by approximately 70 domain concepts. All 641 retrieval provenance claims, 287 attached mappings and 328 returned path steps were supported by the respective vocabulary tables.

The single ancestor path not returned under the specified query constraints was investigated separately. The pair comprised a LOINC serum test and the LOINC “Laboratory” class. The only connecting path passes through a LOINC grouping concept in the Observation domain, outside the domain specified in the query. Removing the domain restriction returned the expected two-step path.

#### Interface consistency

Twenty matched phrases and concept requests returned equivalent content across the available interfaces after accounting for formatting. All 60 requests in a separate sequential REST test retained the embedding retrieval channel.

#### Automated test coverage

The automated test suite covers the shared implementation and functionality specific to individual deployment configurations. Additional tests were exercised in environments providing the database, model and extension capabilities relevant to each test.

| Environment | Cases passed |
|---|---|
| Core suite | 1,533 |
| Seeded PostgreSQL | 32 |
| DuckDB with live embedding provider | 5 |
| Prompt Registry installed | 2 |
| Knowledge-pack concept validity, both study stores | 1 |
| PostgreSQL with full-text search and local chat model | 1 |
| Total collected cases | 1,574 |
| Separate DuckDB runtime suite | 39 |

Release build, test and publication jobs also passed. The full contract-probe case exercises both full-text search and model-assisted operations and was therefore run against the PostgreSQL study store with an additional local chat model (Qwen2.5 14B through Ollama). It passed in all three runs.

The separate DuckDB runtime suite verifies operation under the embedded database configuration, including correct reporting of graph availability and the absence of full-text search.

#### Capability exposure and model availability

Capability exposure was assessed across five model provider configurations using a common DuckDB vocabulary bundle. Holding the vocabulary backend constant allowed changes in tool registration, discovery and runtime behaviour to be examined in relation to model configuration and availability.

#### Plugin failure handling

Failures were intentionally introduced through the normal plugin loading and calling paths to assess continued availability of core vocabulary operations. Core lookup and search survived import, prerequisite, build, registration and runtime failures. Failed registration left no partial tools, duplicate identities were reported, and a runtime error returned an incident identifier without exposing the exception text. A slow plugin delayed startup. A plugin that deliberately changed a core method affected search, which shows why the host must trust code that runs in its process.

### S5. RETRIEVAL CHARACTERISTICS

#### Offline nearest-neighbour agreement and latency

The offline benchmark assessed agreement between the DuckDB index and exact nearest-neighbour search. The 200 inputs comprised 180 selected concept names from embedded vocabularies and 20 clinical phrases. After warm-up, we compared unfiltered HNSW results with exhaustive cosine search across the same 1,258,442 vectors, allowing ties at the cutoff.

Mean top-10 agreement was 98.85%, top-1 agreement was 100%, and the complete top 10 agreed for 94.5% of queries. Median index search took 10.60 ms, query embedding took 28.81 ms, and the application tool path took 107.66 ms. DuckDB uses an exact scan for filtered vector queries. Median time was 78.19 ms for active concepts and 32.74 ms with the additional Condition filter.

#### PostgreSQL result completeness under filters

For each of 81 stored query vectors, ten neighbours were requested under four filter conditions. Short results were repeated using exhaustive search.

| Filter | Returned all 10 | Median (ms) | Short results | Exhaustive follow-up |
|---|---|---|---|---|
| None | 100% | 11.1 | 0 | – |
| Active only | 100% | 9.1 | 0 | – |
| Standard and active | 96.3% | 10.3 | 3 | All 3 returned 10 |
| Condition and active | 64.2% | 121.8 | 29 | All 29 returned 10 |

Exhaustive search recovered 10 results in every short case, at a higher cost. In a separate test of seven text queries, the tool flagged the one response that returned zero of the requested 10. A further check used 100 query vectors from each target domain (Condition, Measurement, Drug and Procedure). All of those same-domain searches returned 10 results.

The benchmark recorded a configured HNSW search breadth of 200. The benchmark measured agreement and result completeness on one workstation. Clinical relevance requires separate evaluation.

#### Retrieval channel availability

We ran 20 shared phrases against each store’s own vocabulary to check which lexical channels were available and whether they returned evidence. PostgreSQL returned grounding and candidate bundles for all 20. DuckDB returned grounding for 15 and bundles for 16. DuckDB had no full-text sidecar, and its normalised search required a scope. The two stores differed in both vocabulary content and available retrieval channels.

### S6. RELEASED EXTENSION ASSESSMENT

Groundworkers and all five published extensions were installed together from PyPI in one clean environment, and every check below ran in that environment. Core package files matched the wheel hashes before and after the extensions were installed. With the full stack configuration, the registered surface increased from 40 core tools and 4 prompts to 53 tools and 10 prompts, and all four runtime plugins loaded in the same server. Delta Vocabulary Management adds no tools. Semantic Projection and Delta Vocabulary Management were also exercised with the offline study vocabulary.

#### Semantic Projection

The default offline configuration exposed all three projection tools. A numeric measurement produced the expected concept and value; supplying a unit concept as the measurement concept failed domain validation and produced no rows. A configured shape produced linked diagnosis and tumour-size fragments. These checks used synthetic records and a read-only DuckDB vocabulary.

The tagged suite passed all 26 cases, and an additional study test, which exercised the installed plugin over MCP with the study vocabulary, also passed. The diagnostic tests confirmed that core tools remained available when the plugin failed to build and that detailed diagnostics were sent to the operator log.

#### Delta Vocabulary Management

The plugin provides setup and readiness checks and adds no MCP tools; its command-line tool builds the vocabulary that Groundworkers serves. We used the example release from the tagged test fixtures, whose concepts are invented, with the study DuckDB vocabulary as host. The unmodified descriptor was rejected because it supersedes a vocabulary that exists only in the test fixtures. With that declaration removed, the release validated with five warnings, installed, and was composed into a profile. The profile lock recorded the host vocabulary version and the checksums of the release and descriptor. Groundworkers, started with the generated serving configuration, exposed the same tools as the vocabulary-only configuration. Release concepts resolved by identifier and by exact search, with their ancestors and a custom relationship from the release, and host concepts remained available.

The tagged suite passed all 159 cases. Release 0.3.2 removes a temporary lock file that a newer version of a configuration library left beside the generated serving configuration.

#### Catalogue compatibility testing

The Groundworkers Plugin Catalogue sends compatibility requests to eligible component repositories for a selected host version and Python versions. Each repository runs and reports its own checks. Prompt Registry, Concept Grounding and Comparator Recommender check a component wheel against the minimum and latest supported Groundworkers releases for each configured Python version. The catalogue records declared support ranges and observed results separately. See the catalogue compatibility protocol.

### S7. IMPLEMENTATION INVENTORY

Implementations were classified by the role of the standard vocabulary in the computational task. Categories are nonexclusive. The accompanying inventory records component-level source references and publication status; these are not inferred from the functional classification.

†Publicly released. Other implementations are private and available on request.

The inventory establishes implemented functional scope, not adoption, production use or effects on clinical or research decisions. Selected public components were assessed separately in S6.

### S8. CONTEXTUAL KNOWLEDGE

The NACC UDS v4 pack was developed from simulated source data. No inspected pack was tied to a named site.

#### Configuration precedence

A configured pack with the same layer and name as a bundled pack replaced it in full, including removal of files absent from the configured pack. Cross-layer priority was not assessed.

### S9. ARCHITECTURAL COMPARISON WITH RELATED SYSTEMS

#### Scope and approach

Related systems were examined according to their primary architectural role: shared OMOP vocabulary infrastructure (WebAPI, Hecate, OMOPHub and concept-omcp) ^11–13,18^; applications that incorporate vocabulary reasoning (Chen et al., ASCENT, StudyAgent, FastOMOP and cohort-builder-agents) ^2,34–37^; and terminology infrastructure outside OMOP (Snowstorm and medical-terminologies-mcp). ^32,38^ The comparison considered the operations provided, the evidence returned, deployment arrangements and the mechanisms available for independent contributions. Integrating a specific externally maintained resource differs from providing a general mechanism through which different communities can contribute, so the comparison distinguishes resource-specific integration from general-purpose extensibility.

Findings are based on published literature, technical documentation and static inspection of source code at the versions given in the references. Comparator software and tests were not executed, and mechanisms not identified in the examined sources are not assumed to be absent. The hosted OMOPHub backend and the complete FastOMOP demonstration repository were not available for inspection. Groundworkers was described from release 0.19.1 and the released extensions assessed in S6.

#### Vocabulary operations and evidence

WebAPI provides database-backed vocabulary and concept-set operations. Hecate and concept-omcp focus on vocabulary retrieval, including semantic search. OMOPHub offers a broader range of operations, including mapping and relationship traversal. ^13,39^ Snowstorm and medical-terminologies-mcp provide terminology services outside OMOP. Deployment arrangements differ: OMOPHub relies on provider-hosted computation, WebAPI is a self-hosted service, Hecate is available both as a public hosted service and for self-hosting, and concept-omcp supports local retrieval. Groundworkers supports direct Python use as well as REST and MCP access, over PostgreSQL or DuckDB. The systems return different forms of evidence: vocabulary release information and relationship metadata in WebAPI, similarity scores and hierarchy information in Hecate, and optional match explanations and typed relationship paths in OMOPHub. ^13,39^ Groundworkers returns comparable retrieval and relationship evidence and, in its mapping operations, records the retrieval channels and intermediate concepts through which each candidate standard concept was reached.

#### Mechanisms for independent contributions

Reusing existing functionality, or configuring predefined capabilities, differs from extensibility, in which new capabilities or resources are introduced through defined mechanisms without modifying a shared core. Table S8 summarises the mechanisms identified for three forms of contribution: software, specialist knowledge and workflow guidance. WebAPI provides a precedent for independent software extension through separately distributed plugins and replaceable search providers. WebAPI and Hecate incorporate the externally maintained PHOEBE recommendations through dedicated integrations, and Snowstorm supports independently maintained terminology editions and extensions. The Snowstorm MCP server also bundles Agent Skills for SNOMED CT workflows. MCP prompts and Agent Skills provide established formats for packaging procedural guidance. ^16,33^

#### Application-level systems

Application-level systems separate vocabulary components in different ways. Chen et al. separate vocabulary tools from procedural guidance for concept-set authoring, and StudyAgent delegates vocabulary retrieval to configurable providers, including Hecate. ASCENT provides a reusable medical coding service implementing a retrieval, language-model filtering and expansion strategy. FastOMOP separates governance, observability and orchestration from pluggable agent teams, and cohort-builder-agents supports configurable specialist knowledge within cohort construction. These systems address particular research or clinical tasks rather than infrastructure shared across applications.

#### Synthesis

The individual mechanisms implemented in Groundworkers have precedents. A comparable combination of shared OMOP vocabulary operations with distinct mechanisms for independently developing and combining computational capabilities, contextual knowledge and workflow guidance was not identified in the implementations examined. The comparison establishes architectural positioning, not comparative performance or clinical effectiveness.

### S10. REPRODUCIBILITY

The technical validation record accompanying the manuscript gives the assessed release, software versions, test commands, configurations and retained run outputs. The machine-readable evidence tables provide deployment counts, verification denominators, vocabulary and embedding coverage, and extension and pack inventories. A release-ready supporting package containing the validation record, selected sanitised run outputs, scripts, configurations and instructions has been prepared but is not yet publicly available. It omits the PostgreSQL study store, comparator data, and vocabulary and embedding bundles. PostgreSQL study data and comparator data require separate authorised access. Reconstructing the offline assessment requires the DuckDB bundle and the model configured for that bundle; redistribution terms for vocabulary data and derived embeddings must be confirmed before any bundle is released.

